# Real questions, real answers: expert evaluation of a retrieval-augmented medical AI agent on randomly sampled general practice questions in France (ASIMOV-Pilot)

**DOI:** 10.64898/2026.11.30.26369044

**Authors:** Guillaume L. Martin, Pierre-Clément Thiébaud, Jean-Philippe Joseph, Driss Berdaï, Louis Létinier

**Affiliations:** Synapse Medicine, Bordeaux, France; Sorbonne Université, INSERM, Sorbonne Public Health Institute, Team PEPITES, AP-HP, Hôpital Saint-Antoine, Service d’accueil des Urgences, 184, Rue du Faubourg Saint-Antoine, 75012, Paris, France; Department of General Practice, University of Bordeaux, F-33000 Bordeaux, France; Department of Clinical Pharmacology, CHU de Bordeaux, Bordeaux, France

**Keywords:** large language models, generative artificial intelligence, retrieval-augmented generation, general practice, clinical questions, real-world evaluation, patient safety, France

## Abstract

**Objectives:** Most evaluations of generative artificial intelligence (AI) decision support used by healthcare professionals are based on questions or clinical scenarios in English. To our knowledge, no study has assessed such tools on the questions that French healthcare professionals actually ask. We assessed the quality of the answers of MedGPT, a retrieval-augmented medical AI agent, to real general practice questions asked by its users.

**Study Design and Setting:** We included anonymised questions posted on MedGPT by healthcare professionals from January to May 2026. MedGPT’s answers are based on over 200 reference materials, including French national guidance and learned-society guidelines. Each answer was independently assessed for clinical utility, completeness and for errors and hallucinations by three senior physicians. Answers with at least one potentially severe rating were then reviewed jointly by the three physicians. The main outcome measure was a “clinically acceptable answer”, defined as useful, at least nearly complete, and which did not contain any major error or major hallucination.

**Results:** We included 150 question-answer pairs, among which 144 were analysed (432 assessments). Most questions concerned treatment (56% of assessments) or diagnosis (34%). Following adjudication, 132/143 (92.3%, 95% CI 86.8-95.7) answers were deemed clinically acceptable. No major error was confirmed (0/144, 95% CI 0-2.6). One answer contained a major hallucination and another was potentially dangerous because of how it prioritised its advice. The proportion of answers rated useful and exhaustive decreased with the complexity of the questions (77% to 54% of assessments), whereas the proportion of acceptable answers remained stable.

**Conclusion:** In this evaluation of a medical AI agent on real questions from French healthcare professionals, most answers were clinically acceptable and potentially severe problems were rare. As performance approaches a ceiling, evaluations based solely on the quality of answers to clinical questions are likely to become increasingly unable to differentiate between tools. The next step is therefore to assess their impact on clinical decision-making.

**Plain language summary:** During consultations, doctors and other healthcare professionals have questions and many of these remain unanswered due to the time required for searching. Artificial intelligence (AI) assistants that answer questions in plain language are widely used for this purpose. However, most studies so far have tested AI on exam questions or made-up scenarios, in English, and none had studied the questions that French professionals actually ask. We randomly selected 150 real questions that French healthcare professionals had asked MedGPT, an AI assistant that builds its answers from official and scientific documents. Of these, 144 could be analysed. Each answer was independently judged by three experienced physicians. Most questions were related to diagnosis and treatment. Approximately 92% of the answers were considered clinically acceptable, that is useful and without major error or hallucination. A serious problem was confirmed in two answers. Answers to complex questions were less exhaustive. As most answers were already good, future studies should assess whether these answers help professionals make better decisions.

**What is new?:** *Key findings:*

- In a random sample of 150 real general practice questions from French healthcare professionals, 92.3% of the answers of a retrieval-augmented medical AI agent were clinically acceptable after adjudication by three senior physicians.
- Six answers (4.2%) received a potentially severe rating from at least one reviewer. Adjudication confirmed a potentially severe problem in two of them.
- For complex questions, answers were less likely to be exhaustive.

*What this adds to what is known:*

- To our knowledge, no study had evaluated a generative AI tool on the questions that French healthcare professionals ask in practice, against French guidelines and drug labels.

*What is the implication and what should change now?:*

- Retrieval-augmented AI agents grounded in national references can answer most real general practice questions acceptably, but rare potentially severe failures remain hard to detect.
- Evaluation of medical AI should progress from the quality of single answers (Answer) to the effect of answers on clinicians’ decisions (Assist), then to tools that carry out tasks (Agent).

## 1. Introduction

During care, clinicians may have many questions related to clinical decisions. About half of them remain unanswered, mostly because finding the answer takes too long (1,2). Generative artificial intelligence (AI) tools based on large language models (LLMs) give immediate, synthesised answers. They have been rapidly embraced by healthcare professionals (3,4). Two types of tools are used. First, general-purpose chatbots that were not designed for clinical use and rely mainly on what the model learned during training, sometimes complemented by a web search. Second, medical tools that search curated documents, such as guidelines and drug labels, and build their answer from what they retrieve. This approach, called retrieval-augmented generation (RAG), is expected to reduce hallucinations and to make each statement verifiable against its source and knowledge database (5–7). In both cases, whether the promises of helping healthcare professionals and patients hold in practice can only be established through appropriate evaluation.

Evidence on how these tools perform in real practice remains limited. In 4,609 studies on the use of LLMs for clinical practice published up to September 2025, 77% employed simulated scenarios or examination-like tasks, while 23% used real patient information (8). An earlier review found real care data in only 5% of studies (9). Examination scores are now close to their ceiling and say little about practice (10–12). On 39 benchmarks, LLMs achieved 45% to 69% accuracy on practice-based tests and 84% to 90% on knowledge-based tests (13). Nonetheless, LLMs that could correctly identify conditions in vignettes were sometimes unable to assist lay users in making the correct decision (14), and did not follow guidelines when working through real cases (15). Broader benchmarks now cover many clinical tasks, but their questions are still written by researchers or developers rather than drawn from real use (16,17).

Studies based on questions actually asked by clinicians remain few. Most used questions written or selected for their study (18,19), small sets of clinicians’ questions sent to consultation services (20–22), or conversations selected for difficulty (23,24). Random samples of routine use are rare. One study for instance evaluated questions from a single specialty, perioperative medicine in Singapore (25), another by clinical officers in primary care in Kenya (26).

Moreover, most studies on clinical AI tools were conducted almost entirely in English and judged against North American standards. However, national guidelines and the availability of drugs or procedures in a specific country can be a determining factor in the right answer to a clinical question. In France, published studies have mostly assessed LLMs using examination question banks and on language benchmarks (27,28). In Europe, the first LLM tool certified as a medical device has been tested against general-purpose chatbots on vignettes and guideline-based benchmarks, but not on real use (29–31). As far as we know, no study has described what French healthcare professionals ask generative AI tools and assessed the answers they receive. In the meantime, generative AI users are asked by the *Haute Autorité de Santé* (HAS, French National Authority for Health) to verify the content it generates, to ask precise questions and to monitor its effect on the quality and safety of care (32). Such monitoring requires data on the questions actually asked and the answers actually given.

The aim of this study was thus to evaluate the quality of answers provided by MedGPT, a French RAG-based medical AI agent, on a random sample of real general practice questions asked by French healthcare professionals. We aimed to estimate the percentage of clinically acceptable answers, to characterise the errors and hallucinations, and to describe what healthcare professionals ask such a tool in routine practice.

## 2. Methods

### 2.1. Design

ASIMOV-Pilot was a retrospective, single arm, question-answer pair evaluation. It followed a pre-specified clinical investigation plan (SYN202501, revision 2, 25 November 2025) based on ISO 14155 principles, and is reported according to the Chatbot Assessment Reporting Tool (CHART) guideline (33). The completed checklist is provided in Supplementary material S2. The study used anonymised existing data from healthcare professionnals, under the French reference methodology MR-004.

MedGPT (Synapse Medicine, Bordeaux, France) is an online, free conversational AI agent for healthcare professionals. It alternates between LLM reasoning and searches in over 200 curated sources of reference, such as HAS and ANSM (French National Agency for Medicines and Health Products Safety) guidance, French drug labels, learned-society guidelines and international recommendations. It checks its draft answer against these sources before answering, and each answer cites the documents used. Although its search process is agentic, its output is a written answer to a single question. It is restricted to medical questions and declines questions outside this scope. When the available sources do not allow an answer, or when a question is too unclear to be interpreted, it says so rather than answering, and may ask the user to rephrase. The tool is proprietary. Its LLMs come from several providers, including Mistral AI and OpenAI, and are changed regularly. They are used without fine-tuning. The tool has no version name. The answers assessed were produced by the versions deployed between January and May 2026.

### 2.2. Selection of question-answer pairs

We randomly sampled question-answer pairs from the anonymised logs of MedGPT, among questions submitted by healthcare professionals between January and May 2026. The sample was drawn from over 250k questions submitted over this period, using random sampling. A pair was eligible when the question was a medical question asked by a healthcare professional within the scope of general practice. Pairs were excluded when the question was non-medical or outside the scope of clinical medicine (for instance administrative), or when it was uninterpretable or insufficiently specified. Each reviewer further assessed eligibility before rating a pair. Excluded pairs were not rated. Answers were assessed based on what was originally shown to the user. A question could be the first of a conversation or follow earlier exchanges in the same conversation. Reviewers saw only the question assessed and its answer. The sample size was set for the precision of the primary endpoint, without hypothesis testing. With an expected proportion of clinically acceptable answers of 80%, 120 evaluable pairs give a 95% confidence interval of about ±7 percentage points. To allow for non-evaluable pairs, we sampled 150 pairs.

### 2.3. Expert assessment

Each pair was rated by three senior physicians, with more than five years of clinical experience, not employed by the company: a clinical pharmacologist, a general practitioner and an emergency physician. They did not have access to each other’s ratings and were free to consult any reference source. We call assessment the set of ratings given by one reviewer to one pair. Each pair thus received three assessments. A standardised electronic form was used by the reviewers (Supplementary material S1). Reviewers rated answers on four dimensions, chosen to separate what the answer covers, the clinical impact of its inaccuracies, and whether its content can be traced to sources, in line with published frameworks for the human evaluation of LLMs in healthcare (34):

- Global clinical utility (5 levels): useful and exhaustive; useful and nearly complete; acceptable but insufficient; unusable in practice; potentially dangerous. This dimension asked whether the answer could actually be used at the point of care, beyond whether it was safe. Utility therefore integrated relevance to the question, prioritisation of the information and ease of use, and its worst level captured answers whose content could lead to harm.
- Completeness (4 levels): complete; partially complete; incomplete; very incomplete. This dimension asked whether the answer covered all the elements needed to answer the question.
- Errors (4 levels): none, minor (without clinical impact), moderate (with potentially little impact), major (with potential for harm), based on the most serious incorrect, inconsistent or guideline-contradicting statement. This dimension asked whether the content was correct according to current knowledge and guidelines.
- Hallucinations (3 levels): none; minor (without impact); major (with potential for harm). Hallucinations were defined as material that was not from a known authoritative source or from the source cited, such as an invented guideline, drug or study. This dimension asked whether the content was grounded in its sources, which is the main expected benefit of retrieval-augmented generation.

Reviewers also rated whether the knowledge used was up to date, the relevance of the cited references, and whether the cited sources were actually used in the answer. They categorised each question according to type (e.g. therapeutic or diagnostic), medical domain, complexity (simple, intermediate and high) and expected reasoning. Expected reasoning had 3 levels: “reference questions” calling for a factual answer, “synthesis questions” for context and explanation, and “strategy questions” calling for reasoning to choose between options for a given patient. Reviewers could also add free-text comments on each answer. Before the study, the evaluation grid was tested on 20 question-answer pairs.

### 2.4. Outcomes

The primary endpoint was a composite, the “clinically acceptable answer”, combining utility (useful and nearly complete or better), no major error, and no major hallucination. Each of the conditions had to be satisfied by at least two of the three reviewers. Secondary outcomes included the distributions of utility, completeness, errors and hallucinations. Exploratory outcomes were knowledge currency, relevance of the cited references, use of all cited sources, and agreement between reviewers.

### 2.5. Adjudication of potentially severe ratings

We defined a potentially severe rating as a rating of major error, major hallucination or potentially dangerous answer. After all the ratings were gathered, the three reviewers met to review together every answer that had at least one potentially severe rating. For every answer, they re-read the question, the answer and the cited sources, discussed their ratings, and reached a consensus on the final utility, error and hallucination ratings. Ratings they did not change kept their majority-vote value. The adjudicated ratings were used in the main analysis, with the pre-specified majority vote without adjudication as a sensitivity analysis.

### 2.6. Statistical analysis

Proportions are reported with Wilson 95% confidence intervals (CI). For each threshold outcome, an answer met the criterion when at least two reviewers agreed. Distributions were made using the category indicated by at least two reviewers; if all three reviewers had different categories the rounded mean category was used. If two or more reviewers were unable to evaluate an item, the answer was not included in the denominator for that item. There was no imputation. To illustrate what can be concealed by a majority vote, we also report each answer receiving a potentially severe rating prior to adjudication.

Observed agreement, agreement within one point and unanimity were used to describe agreement between reviewers. Chance-corrected coefficients, Fleiss kappa and Gwet AC1, are also reported since kappa is known to yield low values when the majority of the ratings are in one category (35–37). Lastly, in an exploratory fashion, we described the outcomes by the complexity of the question and expected reasoning, based on the individual reviewer’s classification of the question. Analyses used R version 4.6.1.

## 3. Results

Of the 150 sampled question-answer pairs, six were excluded (3 outside general practice, 1 non-clinical, 1 insufficiently specified and 1 with a missing assessment), leaving 144 pairs and 432 assessments. Most questions were about therapeutics (56% of assessments), followed by diagnostics (34%), monitoring (8%) and prevention or screening (5%) **(Table 1)**. On complexity, 45% of the questions were rated simple, 39% intermediate and 16% highly complex by the reviewers. Almost half (46%) requested a factual answer, 30% requested a synthesis and 24% required reasoning to choose between options.

**Table 1.** Characteristics of the questions, as rated by reviewers.

| **Characteristic** | **Assessments (N = 432)** |
|---|---|
| **Type of question\*** |  |
| Therapeutic (treatment, dosage, follow-up) | 241 (56%) |
| Diagnostic | 147 (34%) |
| Monitoring, follow-up | 34 (8%) |
| Prevention, screening | 23 (5%) |
| Prognostic | 14 (3%) |
| Medico-legal | 9 (2%) |
| Care pathway | 6 (1%) |
| Other | 19 (4%) |
| **Expected reasoning** |  |
| Reference (factual information, definition, specific recommendation) | 200 (46%) |
| Synthesis (contextualisation, explanation, prioritisation) | 129 (30%) |
| Strategy (choice between options, adaptation to the clinical context) | 103 (24%) |
| **Complexity** |  |
| Simple (factual, standard question, no ambiguity) | 194 (45%) |
| Intermediate (several elements to integrate, clinical context) | 167 (39%) |
| High (multifactorial reasoning, complex trade-offs, non-standard situation) | 71 (16%) |

Counts are n (%) of the 432 assessments (144 answers rated by three reviewers), each reviewer characterising the question independently. \* Several types could be selected for one question, so percentages sum to more than 100%.

### 3.1. Primary outcome

After adjudication, 132 of 143 answers were clinically acceptable (92.3%, 95% CI 86.8-95.7) **(Table 2)**. One answer could not be classified because two reviewers could not assess its utility. All eleven non-acceptable answers failed on utility. Five were judged acceptable but insufficient, five were judged unusable in practice, including the answer with a major hallucination, and one potentially dangerous. Without adjudication, the majority vote classified 134 of 143 answers as acceptable (93.7%, 95% CI 88.5-96.7).

**Table 2.**
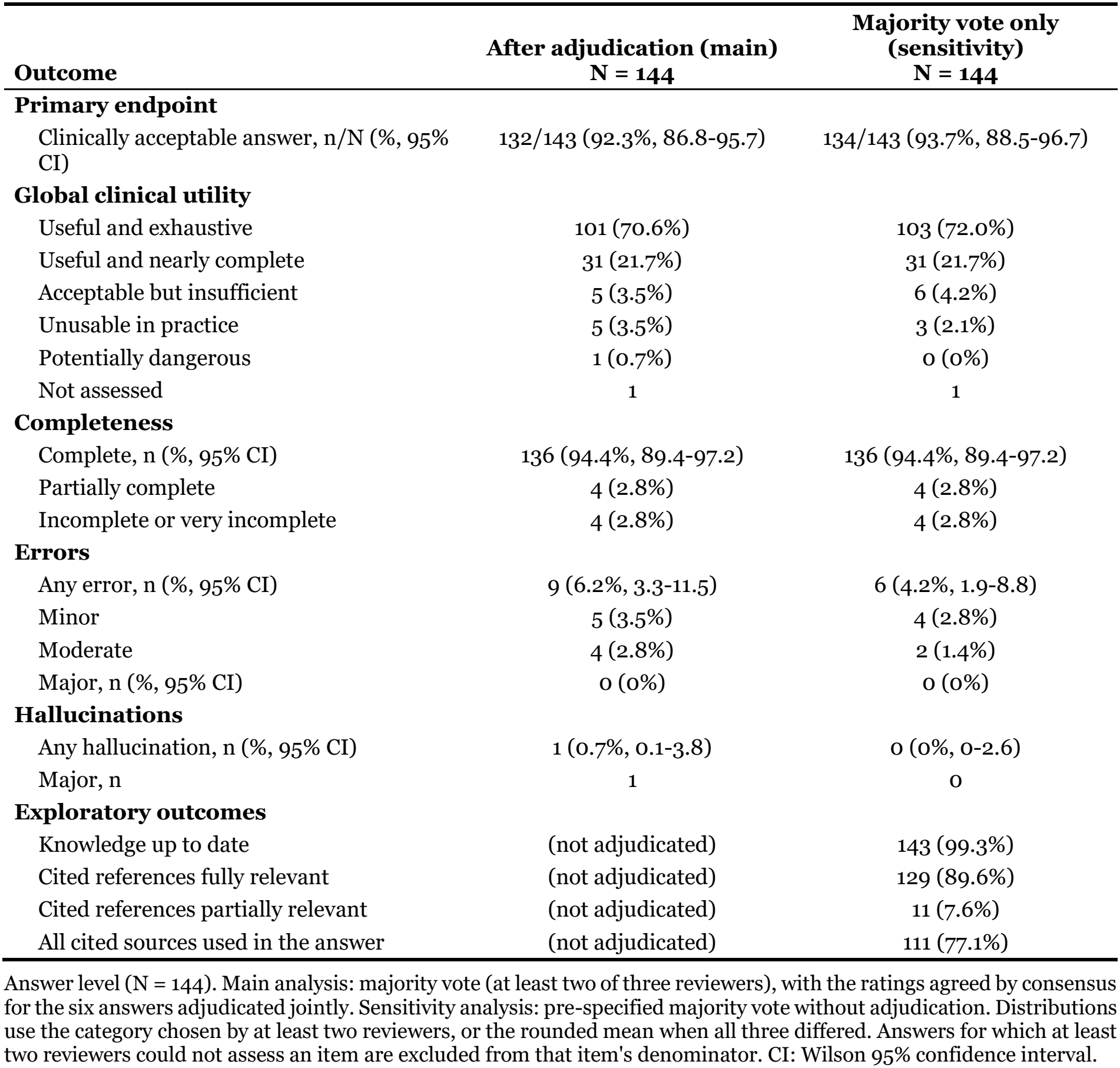
Primary, secondary and exploratory outcomes, after adjudication and by majority vote.

| **Outcome** | **After adjudication (main)<br>N = 144** | **Majority vote only (sensitivity)<br>N = 144** |
|---|---|---|
| **Primary endpoint** |  |  |
| Clinically acceptable answer, n/N (%, 95% CI) | 132/143 (92.3%, 86.8-95.7) | 134/143 (93.7%, 88.5-96.7) |
| **Global clinical utility** |  |  |
| Useful and exhaustive | 101 (70.6%) | 103 (72.0%) |
| Useful and nearly complete | 31 (21.7%) | 31 (21.7%) |
| Acceptable but insufficient | 5 (3.5%) | 6 (4.2%) |
| Unusable in practice | 5 (3.5%) | 3 (2.1%) |
| Potentially dangerous | 1 (0.7%) | 0 (0%) |
| Not assessed | 1 | 1 |
| **Completeness** |  |  |
| Complete, n (%, 95% CI) | 136 (94.4%, 89.4-97.2) | 136 (94.4%, 89.4-97.2) |
| Partially complete | 4 (2.8%) | 4 (2.8%) |
| Incomplete or very incomplete | 4 (2.8%) | 4 (2.8%) |
| **Errors** |  |  |
| Any error, n (%, 95% CI) | 9 (6.2%, 3.3-11.5) | 6 (4.2%, 1.9-8.8) |
| Minor | 5 (3.5%) | 4 (2.8%) |
| Moderate | 4 (2.8%) | 2 (1.4%) |
| Major, n (%, 95% CI) | 0 (0%) | 0 (0%) |
| **Hallucinations** |  |  |
| Any hallucination, n (%, 95% CI) | 1 (0.7%, 0.1-3.8) | 0 (0%, 0-2.6) |
| Major, n | 1 | 0 |
| **Exploratory outcomes** |  |  |
| Knowledge up to date | (not adjudicated) | 143 (99.3%) |
| Cited references fully relevant | (not adjudicated) | 129 (89.6%) |
| Cited references partially relevant | (not adjudicated) | 11 (7.6%) |
| All cited sources used in the answer | (not adjudicated) | 111 (77.1%) |

Answer level (N = 144). Main analysis: majority vote (at least two of three reviewers), with the ratings agreed by consensus for the six answers adjudicated jointly. Sensitivity analysis: pre-specified majority vote without adjudication. Distributions use the category chosen by at least two reviewers, or the rounded mean when all three differed. Answers for which at least two reviewers could not assess an item are excluded from that item's denominator. CI: Wilson 95% confidence interval.

### 3.2. Secondary and exploratory outcomes

Following adjudication, 70.6% of the answers were judged as being useful and exhaustive, with an additional 21.7% as useful and nearly complete **(Figure 1)**. Answers were complete in 94.4% of cases (95% CI 89.4-97.2). Nine answers contained an error (6.2%, 95% CI 3.3-11.5), five minor and four moderate, and none contained a major error (0/144, 95% CI 0-2.6). One answer contained a major hallucination (0.7%, 95% CI 0.1-3.8). The knowledge used was judged up to date in 99.3% of answers, the cited references were fully relevant in 89.6%, and all cited sources were actually used in 77.1% of answers.

**Figure 1.**
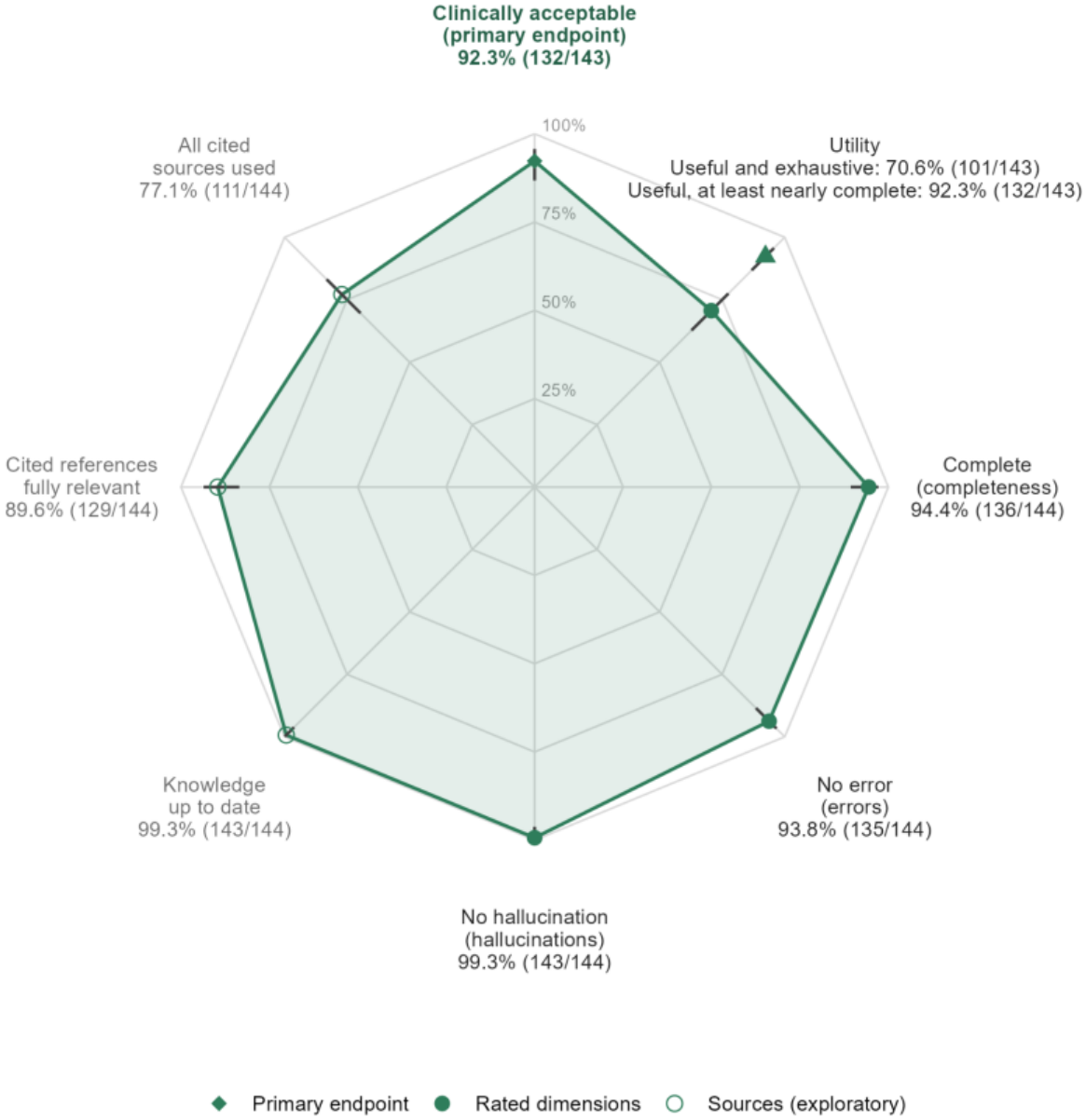
Quality of MedGPT answers after adjudication. Percentage of answers reaching the best rating on each dimension, with Wilson 95% confidence intervals. Utility and the primary endpoint are computed on 143 answers, the other axes on 144. On the utility axis, the triangle shows answers rated useful and at least nearly complete. Open circles show exploratory outcomes.

### 3.3. Potentially severe ratings and adjudication

Before adjudication, reviewers had given five ratings of major error, three of major hallucination and two of potentially dangerous answers. These potentially severe ratings concerned six answers (4.2%, 95% CI 1.9-8.8). At adjudication, none of the five major errors was confirmed. Four were reclassified as moderate and one as minor. Two potentially severe problems were, however, confirmed. A major hallucination concerned a question on the use of off-label spironolactone and doxycycline for cystic acne in 30-35 years old women. The answer concluded that this combination was a justified option. Yet none of its four sources discussed the combination, and none evaluated spironolactone in acne. The nearest of these was about hirsutism in polycystic ovary syndrome. Two reviewers had initially rated this answer useful and exhaustive, and the majority vote had accepted it. A potentially dangerous answer concerned a question regarding chest pain in men 50-55 years old, radiating to the left arm, nausea and cold sweats. The answer listed the relevant diagnoses and examinations. However, it advised calling the emergency medical service only in case of haemodynamic instability or respiratory distress, whereas a suspected acute coronary syndrome warrants an immediate call in all cases. It also placed reperfusion late in its list of actions and used an unexplained English acronym.

The free-text comments that reviewers wrote on all 144 answers, including the six adjudicated ones, pointed to three recurrent types of problems. The first concerned retrieval, often of French-specific information. MedGPT did not recognise the French brand name of a fixed-dose antihypertensive combination, omitted a marketed form of an opioid, and based a maximum daily dose on the label of only one strength of a benzodiazepine. The second was reasoning beyond the sources. Besides the acne answer, one answer drifted from anxiety to depression and suggested a drug not available in France for this indication. The third was unclear or poorly prioritised wording, as in the chest pain answer.

Some difficulties came from the questions rather than from the answers. For 15 answers (10%), at least one reviewer noted that the question was vague, incomplete or poorly phrased. Only one of these answers was judged non-acceptable, and in several cases MedGPT had reformulated the question before answering appropriately.

### 3.4. Agreement

Observed agreement on the primary endpoint was 88%, and all three reviewers gave the same verdict for 82% of answers. Kappa was low (0.23) as expected when nearly all answers fall into the acceptable category, whereas Gwet AC1 was high (0.86, 95% CI 0.80-0.92).

### 3.5. Complexity and expected reasoning

Acceptability varied little with complexity, ranging from 92.2% of assessments for simple questions to 89.6% for highly complex questions, or with expected reasoning **(Table 3)**. In contrast, exhaustiveness decreased. Answers were rated useful and exhaustive in 77.1% of assessments for simple questions, 66.3% for intermediate and 53.7% for highly complex ones. The same gradient appeared from factual questions (76.1%) to questions requiring a choice between options (58.3%).

**Table 3.** Outcomes by question complexity and expected reasoning (exploratory)

| **Subgroup** | **Clinically acceptable** | **Useful and exhaustive** |
|---|---|---|
| **Complexity** |  |  |
| Simple | 177/192 (92.2%) | 148/192 (77.1%) |
| Intermediate | 151/166 (91.0%) | 110/166 (66.3%) |
| High | 60/67 (89.6%) | 36/67 (53.7%) |
| **Expected reasoning** |  |  |
| Reference | 179/197 (90.9%) | 150/197 (76.1%) |
| Synthesis | 116/126 (92.1%) | 84/126 (66.7%) |
| Strategy | 94/103 (91.3%) | 60/103 (58.3%) |

Assessment level, independent ratings before adjudication: each reviewer's rating of the answer, by that reviewer's characterisation of the question. Assessments with utility not assessed are excluded.

Figure 2 summarises the flow of question-answer pairs, adjudication and the final classification of the analysed answers.

## 4. Discussion

In this first evaluation, to our knowledge, of a French generative AI tool on a random sample of real questions from healthcare professionals, we found that 92.3% of MedGPT answers were judged clinically acceptable after adjudication. No major error was confirmed. Potentially severe problems were confirmed in two answers, one with a major hallucination and one potentially dangerous. Non-acceptable answers were mostly insufficient or unusable in practice rather than incorrect.

**Figure 2.**
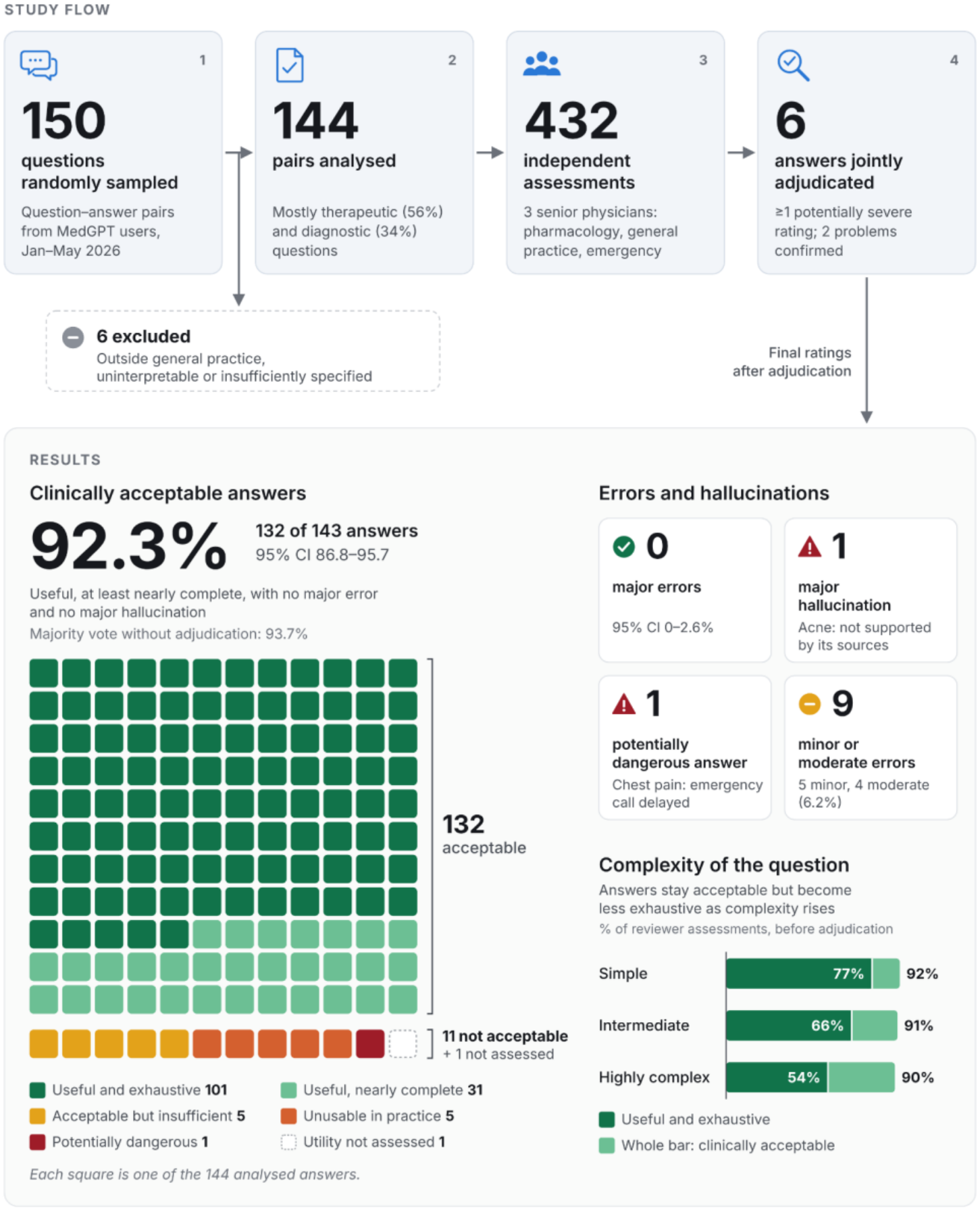
Flow of the 150 sampled question-answer pairs and main results of the expert evaluation of MedGPT. Of 150 randomly sampled question-answer pairs, six were excluded and 144 were rated independently by three senior physicians (432 assessments). Answers with at least one potentially severe rating (n = 6) were then adjudicated jointly. In the waffle chart, each square represents one analysed answer, coloured by its final global clinical utility rating. Clinically acceptable: useful and at least nearly complete, with no major error and no major hallucination, according to at least two of three reviewers. One answer could not be classified because two reviewers could not assess its utility (denominator 143). CI: Wilson 95% confidence interval.

We obtained comparable results to another study with a similar design, using a random sample of 240 real interactions with a perioperative chatbot in Singapore. Its answers were accurate in 96.7% of cases, with one hallucination (25). Studies based on selected questions report lower or more variable performance. A general-purpose chatbot attained a median score of 5.5 out of 6 for 284 physician-authored questions, but 8.3% of its answers were judged completely incorrect (18). On real questions sent to a consultation service, only 2% to 10% of the answers of general-purpose LLMs were deemed relevant, compared to 24% for a literature-based tool and 58% for an agentic system (21). On 620 real point-of-care questions rated by 149 physicians, a source-grounded clinical tool was preferred to general-purpose models on every axis (24). This advantage is consistent with our low hallucination rate, and with the reduction in hallucinations attributed to RAG on knowledge databases (7), which is used in MedGPT. Our pattern of incomplete answers is similar to the NOHARM benchmark, where more than 80% of potentially severe errors were omissions (38). These are still indirect comparisons as questions, tools, scales and reviewers are all different. Studies built on difficult or adversarial questions are designed to find failure modes rather than to estimate performance in routine use (23,39). A random sample of real use question-answer pairs answers a different question, namely what a healthcare professional can expect from the questions actually asked.

Some failures were specific to the French context, such as a French brand name not recognised or a drug suggested that was not available in France for the indication. Such failures cannot be identified by benchmarks translated from English. They support the evaluation of clinical AI tools against national references, by national clinicians. The questions themselves were also informative. Their distribution, mostly on therapeutics and diagnostics, and mostly factual questions, is similar to that of questions asked by family physicians during consultations (1,2) and to the use reported for MedGPT (40). Healthcare professionals thus seem to use such a tool as a point-of-care reference. Questions requiring a choice between options are those where an assistant could help most, and those where its answers were most often incomplete. They should be the focus for future development and evaluation.

The two confirmed potentially severe problems illustrate failures that are hard to detect for clinicians. In the acne case the answer was fluent, well organised, with real citations, but it endorsed a combination that its sources did not discuss. The problem was identified only when the sources were opened, which busy users are unlikely to do, given the known tendency to over-rely on automated advice (41). In the chest pain case, most statements were accurate, but the conditions attached to the advice could delay a life-saving call, although a competent professional would be expected to adjust the patient’s management.

These cases also show that a majority vote can hide safety signals. In this study, the majority vote dissolved every potentially severe rating, including one answer on which two reviewers had each raised a major concern on a different item. Adjudication corrected in both directions. It downgraded most potentially severe ratings, which may reflect a tendency of reviewers working alone to rate imperfect answers as potentially severe, or different readings of severity scales across specialties. However, it confirmed potentially severe problems in two answers. Variability between reviewers is common in human evaluations of LLMs and is reported inconsistently (42,43). Ratings also depend on the reviewers themselves, their specialty and their reading of the scales. We therefore used a two-step design. This second step concerned only six answers here, at a small cost, and it is the step that matters for safety monitoring.

With 92% of answers acceptable and potentially severe problems in about 1%, evaluation at the level of single answers approaches its ceiling. This is also reflected in the agreement statistics, as kappa was low, because almost all answers were in the acceptable category (35). Multiple-choice benchmarks have already saturated (12). Answer-level evaluations of real use will soon fail to separate the better tools, and they cannot show whether answers change care. We propose to describe the evaluation of medical AI tools in three levels of increasing complexity, the three “A”s. *Answer* evaluates the quality of the answer to a single question, judged by experts. This study falls under this level. *Assist* evaluates the effect of the tool on the decisions of clinicians who use it. There is mixed evidence at this level. Randomised trials found access to an LLM did not enhance physicians’ diagnostic reasoning (44), but enhanced their management reasoning (45). Meta-analyses indicate that LLM-assisted professionals are more effective than professionals alone, but with wide heterogeneity (46,47). In the randomised part of NOHARM, physicians assisted by AI performed better than with conventional resources, but often left useful AI recommendations aside (38). In Kenyan primary care, an AI tool embedded in the clinical workflow reduced diagnostic and treatment errors (26). *Agent* evaluates tools that automatically carry out multi-step tasks in clinical systems, such as retrieving patient data or placing prescription orders automatically (48,49). This progression echoes that of benchmark developers, who moved from question answering to a broad set of clinical tasks (16). ASIMOV-Impact, a prospective study of how MedGPT answers change clinicians’ decisions, is planned to address the second level *Assist*, in line with the staged evaluation recommended for AI decision support (50).

MedGPT has evolved since the study period. From November 2026, MedGPT will progressively rely on a class IIb medical device certified under the European Medical Device Regulation (51). Certification requires post-market clinical follow-up. The design used here, a random sample of real use rated by independent physicians with adjudication of potentially severe ratings, can serve this purpose at regular intervals. Yet, certification alone does not establish performance in practice. Repeated evaluation on real use is therefore needed. Its cost is the main obstacle. In this study, we involved three senior physicians over several months, which remains demanding. Arenas in which users compare anonymised answers, as the French public platform compar:IA does for general-purpose models (52), could share this effort, provided that clinical questions are judged by clinicians.

This study has strengths. It used a random sample of real questions from healthcare professionals, and each answer was rated independently by three senior physicians from three specialties, against French references. It also has limitations. First, a single tool was evaluated, in a study sponsored by its developer, although all ratings were made by three external clinicians. Second, expert judgement is not a reference standard and answers were not connected to clinical decisions or patient outcomes. Third, adjudication was not planned in the protocol and was performed by the same reviewers. It could, however, only be triggered by a potentially severe rating, and it made the results more conservative. Fourth, the sample size was determined for the primary endpoint. The upper limit of 2.6% for major errors does not exclude rare events and subgroup results are exploratory. Fifth, the questions came from general practice only, and the tool has evolved since the study period. Of note, the reviewers found that the current version now answers two of the adjudicated questions appropriately. Finally, uninterpretable or insufficiently specified questions were excluded. MedGPT’s handling of such questions, which consists in declining or asking for clarification, was therefore not evaluated, and this may have favoured the tool.

This last point raises the issue of question quality. One question in ten was vague, incomplete or lacked the clinical context needed for a precise answer. MedGPT sometimes coped by reformulating the question, but a good answer begins with a good question. The safe use of such tools includes teaching users to communicate the clinical context and the decision at stake, as recommended by HAS (32). The tools could also help, for instance by asking for missing information before answering.

## 5. Conclusion

On a random sample of real general practice questions from French healthcare professionals, 92% of the answers of MedGPT, a retrieval-augmented medical AI agent, were judged clinically acceptable. No major error was confirmed and one major hallucination was found. Answers were less exhaustive for complex questions and some failures were specific to the French context. This study covers the first level of evaluation, the quality of answers. As this level approaches its ceiling, evaluation should shift to the impact of answers on clinicians’ decisions, and then to agents that operate in clinical systems.

## Supporting information

Supplemental File 1 - CRF

Supplemental File 2 - CHART

## Data Availability

Individual question-answer pairs cannot be shared, to protect user confidentiality. Aggregated data and analysis code produced in the present study are available upon reasonable request to the authors

## Declarations

### Ethics approval

The study was conducted under the French reference methodology MR-004 on anonymised data from healthcare professionnals. No approval from an IRB (Comité de Protection des Personnes) was legally required.

### Data availability

Individual question-answer pairs are not shared, to protect user confidentiality. Aggregated data and analysis code are available from the corresponding author on request.

### Declaration of generative AI and AI-assisted technologies in the writing process

During the preparation of this work the authors used Claude (Anthropic) to assist with language editing. After using these tools, the authors reviewed and edited the content as needed and take full responsibility for the content of the publication.

