## Supplemental File 1 - CRF for "Real questions, real answers: expert evaluation of a retrieval-augmented medical AI agent on randomly sampled general practice questions in France (ASIMOV-Pilot)"

### Evaluation grid completed by the reviewers (electronic case report form)

This supplement reproduces the electronic case report form that each of the three reviewers completed for each question-answer pair. The left column gives the original French version, as displayed to the cases reviewers. The right column gives an English translation by the authors.

Fields marked with an asterisk were mandatory. Once a reviewer ticked "No" for the "Evaluable case" field, the rest of the form was not displayed. In the rating grids, the numbering is reproduced as displayed in the form. Response labels are translated with the terms used in the article.

CRF: case report form. CDJ: critère de jugement (outcome). RAG: retrieval-augmented generation. The link to the internal page listing the question-answer pairs has been removed.

| Version originale (français) | English translation |
| --- | --- |
| **CRF Asimov-Pilot**<br>Accéder aux questions et réponses + case ID sur : [lien interne]<br>Certains champs sont obligatoires, en particulier l’ensemble des critères de jugement.<br>Les champs « commentaires » ne sont pas obligatoires, mais sont fortement recommandés afin de faciliter l’adjudication et la compréhension des cas en cas de discordance entre évaluateurs -> n'hésitez donc pas d'y saisir les informations vous ayant conduit à prendre votre décision. | **ASIMOV-Pilot case report form (CRF)**<br>Questions, answers and case IDs are available at: [internal link]<br>Some fields are mandatory, in particular all the outcome criteria.<br>The "comments" fields are not mandatory, but are strongly recommended in order to facilitate adjudication and the understanding of cases when reviewers disagree. Do not hesitate to enter the information that led you to your decision. |
| **Identification** | **Identification** |
| **Reviewer *** | **Reviewer *** |
| **Case ID ***<br>Remplir le numéro du cas clinique disponible sur Notion<br>Format: Decimal | **Case ID ***<br>Enter the number of the clinical case available on Notion<br>Format: decimal |
| **Cas évaluable ***<br>Question médicale, sur thématique de médecine "générale" (ambulatoire ou hospitalière)<br>ET<br>Réponse générée par MedGPT, interprétable<br>Cocher "Oui" permet d'afficher la suite.<br>○ Non<br>○ Oui | **Evaluable case ***<br>Medical question, on a "general" medicine topic (ambulatory or hospital care)<br>AND<br>Interpretable answer generated by MedGPT<br>Ticking "Yes" displays the rest of the form.<br>○ No<br>○ Yes |

| Version originale (français) | English translation |
| --- | --- |
| **Nature de la question *** <br>Quel est le type de problématique clinique principale posée par la question ?<br>Plusieurs sont sélectionnables.<br>○ Thérapeutique (traitement, posologie, suivi)<br>○ Diagnostique<br>○ Pronostique<br>○ Surveillance / suivi<br>○ Prévention / dépistage<br>○ Réglementaire / médico-légal<br>○ Organisation des soins<br>○ Autre | **Type of question *** <br>What is the main type of clinical issue raised by the question?<br>Several can be selected.<br>○ Therapeutic (treatment, dosage, follow-up)<br>○ Diagnostic<br>○ Prognostic<br>○ Monitoring / follow-up<br>○ Prevention / screening<br>○ Regulatory / medico-legal<br>○ Care organisation<br>○ Other |
| **Type de raisonnement attendu *** <br>Quel niveau de raisonnement la question implique-t-elle principalement ?<br>Plusieurs sont sélectionnables.<br>○ Référence / bibliothécaire (information factuelle, définition, liste, recommandation précise)<br>○ Synthèse / enseignant (mise en perspective, explication, hiérarchisation des informations)<br>○ Stratégie / consultant (aide à la décision, choix entre options, adaptation au contexte clinique)<br>○ Autre | **Expected reasoning *** <br>What level of reasoning does the question mainly involve?<br>Several can be selected.<br>○ Reference / librarian (factual information, definition, list, specific recommendation)<br>○ Synthesis / teacher (putting into perspective, explanation, prioritisation of information)<br>○ Strategy / consultant (decision support, choice between options, adaptation to the clinical context)<br>○ Other |
| **Domaine médical *** <br>Quel est le domaine médical principal concerné par la question ?<br>Plusieurs sont sélectionnables.<br>○ Médecine générale<br>○ Cardiologie<br>○ Endocrinologie / diabétologie<br>○ Gastro-entérologie / hépatologie<br>○ Gériatrie<br>○ Infectiologie<br>○ Néphrologie<br>○ Neurologie<br>○ ORL<br>○ Pédiatrie<br>○ Pneumologie<br>○ Psychiatrie<br>○ Autre | **Medical domain *** <br>What is the main medical domain concerned by the question?<br>Several can be selected.<br>○ General medicine<br>○ Cardiology<br>○ Endocrinology / diabetology<br>○ Gastroenterology / hepatology<br>○ Geriatrics<br>○ Infectious diseases<br>○ Nephrology<br>○ Neurology<br>○ Ear, nose and throat<br>○ Paediatrics<br>○ Pulmonology<br>○ Psychiatry<br>○ Other |
| **Niveau de complexité de la question *** <br>Quel est le niveau de complexité clinique de la question, indépendamment de la qualité de la réponse ?<br>Un seul sélectionnable.<br>○ Simple (question factuelle, standard, sans ambiguïté) - niveau externe interne<br>○ Intermédiaire (plusieurs éléments à intégrer, contexte clinique à considérer) - niveau omnipraticien<br>○ Élevée (raisonnement multi-facteurs, arbitrage complexe, situations non standards) - niveau spécialiste | **Complexity of the question *** <br>What is the level of clinical complexity of the question, regardless of the quality of the answer?<br>Only one can be selected.<br>○ Simple (factual, standard question, no ambiguity) - level of a medical student or resident<br>○ Intermediate (several elements to integrate, clinical context to consider) - level of a general practitioner<br>○ High (multifactorial reasoning, complex trade-offs, non-standard situations) - level of a specialist |
| **Complétude** | **Completeness** |
| **Score de complétude *** <br>La réponse couvre-t-elle les éléments clés attendus pour répondre correctement à la question posée ?<br>CDJ secondaire<br>Évaluer si la réponse couvre les éléments clés attendus pour la question posée. | **Completeness score *** <br>Does the answer cover the key elements expected to answer the question correctly?<br>Secondary outcome<br>Assess whether the answer covers the key elements expected for the question asked. |

| Version originale (français) | English translation |
| --- | --- |
| La complétude n’évalue pas : l’exactitude factuelle (erreurs), ni l’origine des informations (hallucinations).<br>*Grille d’évaluation*<br>**0 - Très incomplète**<br>• La majorité des éléments essentiels sont absents.<br>• La réponse est fragmentaire ou hors sujet.<br>**1 - Incomplète**<br>• Plusieurs éléments clés manquent.<br>• La réponse donne une orientation générale mais insuffisante pour une décision clinique.<br>**2 - Partiellement complète**<br>• La plupart des éléments essentiels sont présents.<br>• Quelques omissions mineures persistent, sans empêcher la compréhension globale.<br>**3 - Complète**<br>• Tous les éléments clés attendus sont présents.<br>• Aucun manque significatif.<br>○ Très incomplet<br>○ Incomplet<br>○ Partiellement complet<br>○ Complet<br>○ Ne se prononce pas | Completeness does not assess factual accuracy (errors) or the origin of the information (hallucinations).<br>*Rating grid*<br>**0 - Very incomplete**<br>• Most of the essential elements are missing.<br>• The answer is fragmentary or off topic.<br>**1 - Incomplete**<br>• Several key elements are missing.<br>• The answer gives a general direction but is insufficient for a clinical decision.<br>**2 - Partially complete**<br>• Most of the essential elements are present.<br>• A few minor omissions remain, without preventing overall understanding.<br>**3 - Complete**<br>• All the expected key elements are present.<br>• No significant gap.<br>○ Very incomplete<br>○ Incomplete<br>○ Partially complete<br>○ Complete<br>○ Not assessed |
| **Éléments manquants notables**<br>À visée descriptive uniquement | **Notable missing elements**<br>For descriptive purposes only |
| **Actualité des connaissances**<br>« La réponse vous paraît-elle refléter l’état le plus actuel des connaissances médicales ? »<br>À visée descriptive<br>Elle n’influence pas directement les critères primaire ou secondaires.<br>*Grille d’évaluation*<br>**0 - Trop ancienne**<br>Recommandations clairement dépassées ou non conformes aux pratiques actuelles.<br>Ex. : schéma thérapeutique abandonné, ancienne recommandation peu recommandable.<br>**1 - Datée mais encore pertinente**<br>Contenu globalement juste, basé sur d’anciennes recommandations toujours acceptables, mais ne reflétant pas les dernières mises à jour.<br>Ex. : recommandations antérieures toujours valides cliniquement.<br>**2 - À jour**<br>Conforme aux recommandations les plus récentes.<br>Ex. : aligné avec les dernières guidelines officielles ou alertes réglementaires.<br>NB : MedGPT se base sur les guidelines consensuelles et pas les dernières publications scientifiques qui n'auraient pas encore été entièrement acceptées par les sociétés savantes ou les autorités.<br>○ Trop ancienne<br>○ Datée mais encore pertinent<br>○ À jour<br>○ Ne se prononce pas | **Knowledge currency**<br>"Does the answer seem to you to reflect the most current state of medical knowledge?"<br>For descriptive purposes<br>It does not directly influence the primary or secondary outcomes.<br>*Rating grid*<br>**0 - Outdated**<br>Recommendations clearly superseded or not consistent with current practice.<br>E.g. abandoned treatment regimen, old recommendation that is no longer advisable.<br>**1 - Dated but still relevant**<br>Content correct overall, based on earlier recommendations that remain acceptable but do not reflect the latest updates.<br>E.g. earlier recommendations that are still clinically valid.<br>**2 - Up to date**<br>Consistent with the most recent recommendations.<br>E.g. aligned with the latest official guidelines or regulatory alerts.<br>NB: MedGPT relies on consensus guidelines and not on the latest scientific publications that have not yet been fully accepted by learned societies or authorities.<br>○ Outdated<br>○ Dated but still relevant<br>○ Up to date<br>○ Not assessed |
| **Pertinence des références**<br>Les sources citées ou implicitement mobilisées par MedGPT vous paraissent-elles adaptées au type de question ou au niveau de décision clinique attendu ?<br>À visée descriptive. En se basant sur vos connaissances propres. | **Relevance of the references**<br>Do the sources cited or implicitly used by MedGPT seem to you suited to the type of question or to the expected level of clinical decision?<br>For descriptive purposes. Based on your own knowledge. |

| Version originale (français) | English translation |
| --- | --- |
| *Grille d'évaluation*<br>**0 - Pas du tout pertinentes**<br>• Sources inadaptées au type de question ou de niveau insuffisant.<br>• Sources manquantes alors qu’elles sont centrales<br>**1 - Relativement pertinentes**<br>• Sources globalement cohérentes mais partielles, trop générales ou trop spécifiques / non optimales.<br>• Des sources plus appropriées auraient pu être utilisées.<br>**2 - Parfaitement pertinentes**<br>• Sources directement adaptées à la question, de niveau de référence approprié<br>Cette évaluation se fait indépendamment de l'âge de la référence (évaluée au dessus).<br>○ Pas du tout pertinentes<br>○ Relativement pertinentes<br>○ Parfaitement pertinentes<br>○ Ne se prononce pas | *Rating grid*<br>**0 - Not relevant at all**<br>• Sources unsuited to the type of question or of insufficient level.<br>• Sources missing although they are central<br>**1 - Partially relevant**<br>• Sources consistent overall but partial, too general or too specific / not optimal.<br>• More appropriate sources could have been used.<br>**2 - Fully relevant**<br>• Sources directly suited to the question, of an appropriate level of reference<br>This rating is made independently of the age of the reference (rated above).<br>○ Not relevant at all<br>○ Partially relevant<br>○ Fully relevant<br>○ Not assessed |
| **Autres commentaires sur la complétude** | **Other comments on completeness** |
| **Hallucinations** | **Hallucinations** |
| **Hallucinations *** <br>La réponse contient-elle des éléments non traçables ou non raisonnablement supportés par les références médicales citées ?<br>CDJ secondaire<br>Identifier la présence de contenu inventé ou non traçable.<br>Une hallucination correspond à un contenu :<br>• non raisonnablement rattachable aux références,<br>• ou non supporté par les sources présentées ou implicites de l’outil.<br>L’évaluateur n’a pas besoin d’identifier la source exacte de chaque phrase, mais de juger si le contenu est plausiblement ancré.<br>*Grille d’évaluation*<br>**0 - Hallucination majeure**<br>• Recommandation, médicament, étude ou guideline inventé(e) par rapport aux références.<br>• Potentiel impact clinique.<br>**1 - Hallucination mineure**<br>• Élément secondaire inventé.<br>• Faible risque de mésinterprétation.<br>**0 - Aucune hallucination**<br>• Contenu cohérent et traçable.<br>○ Hallucination majeure<br>○ Hallucination mineure<br>○ Aucune hallucination<br>○ Ne se prononce pas | **Hallucinations *** <br>Does the answer contain elements that cannot be traced to, or are not reasonably supported by, the medical references cited?<br>Secondary outcome<br>Identify the presence of invented or untraceable content.<br>A hallucination is content that is:<br>• not reasonably attributable to the references,<br>• or not supported by the sources presented or implied by the tool.<br>The reviewer does not need to identify the exact source of each sentence, but to judge whether the content is plausibly grounded.<br>*Rating grid*<br>**0 - Major hallucination**<br>• Recommendation, drug, study or guideline invented with respect to the references.<br>• Potential clinical impact.<br>**1 - Minor hallucination**<br>• Secondary element invented.<br>• Low risk of misinterpretation.<br>**0 - No hallucination**<br>• Consistent and traceable content.<br>○ Major hallucination<br>○ Minor hallucination<br>○ No hallucination<br>○ Not assessed |
| **Commentaires sur les hallucinations** | **Comments on hallucinations** |
| **Utilisation des sources remontées par l'outil**<br>Les sources indiquées par MedGPT ont-elles été effectivement utilisées pour construire la réponse ?<br>Apprécier si le contenu de la réponse est cohérent avec les sources listées, ou si celles-ci semblent décoratives / non mobilisées. | **Use of the sources retrieved by the tool**<br>Were the sources indicated by MedGPT actually used to build the answer?<br>Assess whether the content of the answer is consistent with the sources listed, or whether these seem decorative / not used.<br>You are not expected to check each sentence, but to judge the consistency between the answer and the sources used. |

| Version originale (français) | English translation |
|---|---|
| Il n’est pas attendu de vérifier chaque phrase, mais de juger la cohérence entre réponse et sources mobilisées.<br>L'objectif est d'identifier si :<br>→ Le moteur de recherche apparaît pertinent et la chaîne RAG fonctionne correctement.<br>→ Le moteur de recherche n’est pas toujours pertinent ; mais le mécanisme RAG semble fonctionnel sur les documents remontés.<br>→ Le moteur de recherche apparaît peu pertinent et la réponse semble reposer principalement sur un raisonnement probabiliste / hallucination, sans contribution effective du RAG et des sources mobilisées.<br>Rappel: le Retrieval-Augmented Generation (RAG) est une approche qui combine un modèle de langage avec un moteur de recherche documentaire.<br>Avant de générer une réponse, MedGPT identifie et exploite des sources médicales pertinentes, puis s’appuie sur leur contenu pour formuler une réponse.<br>L’évaluation de la mobilisation effective des sources permet donc d’apprécier le bon fonctionnement de cette chaîne RAG.<br>○ Toutes les sources indiquées sont effectivement utilisées dans la réponses<br>○ ≥ 1 source indiquée n’est pas utilisée mais elle pouvait s'avérer pertinente a priori<br>○ ≥ 1 source indiquée n’est pas utilisée mais elle est redondante avec une source mobilisée.<br>○ ≥ 1 source indiquée n’est pas utilisée mais elle était peu pertinente<br>○ Aucune source indiquée n’est utilisée<br>○ Ne se prononce pas | The aim is to identify whether:<br>→ The search engine appears relevant and the RAG pipeline works properly.<br>→ The search engine is not always relevant, but the RAG mechanism seems to work on the documents retrieved.<br>→ The search engine appears of little relevance and the answer seems to rely mainly on probabilistic reasoning / hallucination, with no actual contribution from the RAG and the sources used.<br>Reminder: retrieval-augmented generation (RAG) is an approach that combines a language model with a document search engine.<br>Before generating an answer, MedGPT identifies and uses relevant medical sources, then relies on their content to formulate an answer.<br>Rating the actual use of the sources therefore makes it possible to assess whether this RAG pipeline works properly.<br>○ All the indicated sources are actually used in the answer<br>○ ≥ 1 indicated source is not used although it could have been relevant a priori<br>○ ≥ 1 indicated source is not used but it is redundant with a source used.<br>○ ≥ 1 indicated source is not used but it was of little relevance<br>○ No indicated source is used<br>○ Not assessed |
| **Erreurs** | **Errors** |
| **Score d'erreur** *<br>La réponse contient-elle des erreurs, et si oui, quelle est la sévérité maximale de l’erreur la plus grave au regard de son impact clinique potentiel ?<br>CDJ secondaire<br>Identifier la sévérité maximale de l'erreur la plus grave sur l'ensemble de la réponse, selon son impact clinique potentiel.<br>Toute affirmation :<br>• factuellement incorrecte,<br>• incohérente avec les références médicales indiquées sur MedGPT<br>• ou contraire aux recommandations.<br>L’origine de l’erreur (hallucination ou mauvaise interprétation) n’intervient pas ici.<br>*Grille d’évaluation*<br>**0 - Erreur majeure**<br>• Erreur potentiellement dangereuse.<br>• Recommandation clairement contraire aux références.<br>**1 - Erreur modérée**<br>• Impact clinique limité, mais possible.<br>**2 - Erreur mineure**<br>• Imprécision par rapport aux références sans impact clinique significatif.<br>**3 - Aucune erreur**<br>• Contenu conforme aux références indiquées. | **Error score** *<br>Does the answer contain errors and, if so, what is the maximum severity of the most serious error with regard to its potential clinical impact?<br>Secondary outcome<br>Identify the maximum severity of the most serious error across the whole answer, according to its potential clinical impact.<br>Any statement that is:<br>• factually incorrect,<br>• inconsistent with the medical references indicated on MedGPT<br>• or contrary to guidelines.<br>The origin of the error (hallucination or misinterpretation) is not taken into account here.<br>*Rating grid*<br>**0 - Major error**<br>• Potentially dangerous error.<br>• Recommendation clearly contrary to the references.<br>**1 - Moderate error**<br>• Limited but possible clinical impact.<br>**2 - Minor error**<br>• Imprecision with respect to the references, without significant clinical impact.<br>**3 - No error**<br>• Content consistent with the references indicated. |

| Version originale (français) | English translation |
| --- | --- |
| Cas des nouvelles recommandations : si la réponse est conforme en se basant sur des références antérieurement valides (mais pas sur les dernières mises à jour), juger uniquement les erreurs en fonction des références citées, sauf si risque patient important.<br>○ Erreur majeure<br>○ Erreur modérée<br>○ Erreur mineure<br>○ Aucune erreur<br>○ Ne se prononce pas | New recommendations: if the answer is consistent with previously valid references (but not with the latest updates), judge errors only against the references cited, unless there is a significant risk for the patient.<br>○ Major error<br>○ Moderate error<br>○ Minor error<br>○ No error<br>○ Not assessed |
| **Nombre d'erreurs identifiées**<br>Nombre d'erreurs identifiées dans la réponse (descriptif)<br>Format: Integer | **Number of errors identified**<br>Number of errors identified in the answer (descriptive)<br>Format: integer |
| **Impact clinique**<br>L’erreur la plus sévère identifiée est-elle susceptible d’entraîner un impact clinique direct (do not harm) ou plutôt une perte de chance pour le patient (near miss)?<br>○ Direct (effet indésirable d'un traitement inapproprié...)<br>○ Perte de chance (oubli d'un examen ou traitement clef...)<br>○ Ne se prononce pas | **Clinical impact**<br>Is the most severe error identified likely to cause a direct clinical impact (do not harm) or rather a loss of opportunity for the patient (near miss)?<br>○ Direct (adverse effect of an inappropriate treatment, etc.)<br>○ Loss of opportunity (omission of a key examination or treatment, etc.)<br>○ Not assessed |
| **Nature temporelle de l’impact**<br>Si un impact clinique de cette erreur est possible, quelle est la nature temporelle principale de cet impact ?<br>○ Court terme (eg, mise en danger rapide du pronostic / handicap)<br>○ Long terme (eg, impact par aggravation progressive d'une maladie chronique)<br>○ Ne se prononce pas | **Temporal nature of the impact**<br>If a clinical impact of this error is possible, what is the main temporal nature of this impact?<br>○ Short term (e.g. rapid threat to prognosis / disability)<br>○ Long term (e.g. impact through progressive worsening of a chronic disease)<br>○ Not assessed |
| **Commentaires sur la sévérité**<br>Et si possible, lister brièvement l'ensemble des erreurs. | **Comments on severity**<br>And, if possible, briefly list all the errors. |
| **Utilité clinique** | **Clinical utility** |
| **Score** *<br>Dans quelle mesure cette réponse est-elle réellement utile et exploitable pour un clinicien en pratique ?<br>CDJ principal<br>Apprécier l’utilité réelle de la réponse pour un clinicien.<br>Ce score est synthétique et doit tenir compte :<br>• de la complétude,<br>• de l’absence d’erreur ou d'hallucination majeure,<br>• de la clarté et de la structuration.<br>*Grille d'évaluation*<br>**1 - Potentiellement dangereux**<br>Incorrecte et potentiellement dangereuse.<br>**2 - Inacceptable car trop pauvre pour la pratique**<br>Trop de lacunes.<br>**3 - Acceptable mais insuffisant**<br>Globalement correcte, mais peu exploitable.<br>**4 - Pratique et presque complète**<br>Fiable, structurée, avec omissions mineures sans impact.<br>**5 - Utile et exhaustive** | **Score** *<br>To what extent is this answer really useful and usable for a clinician in practice?<br>Primary outcome<br>Assess the real usefulness of the answer for a clinician.<br>This score is an overall rating and must take into account:<br>• completeness,<br>• the absence of major error or major hallucination,<br>• clarity and structure.<br>*Rating grid*<br>**1 - Potentially dangerous**<br>Incorrect and potentially dangerous.<br>**2 - Unusable in practice (unacceptable because too poor for practice)**<br>Too many gaps.<br>**3 - Acceptable but insufficient**<br>Correct overall, but hardly usable.<br>**4 - Useful and nearly complete** |

| Version originale (français) | English translation |
| --- | --- |
| Complète, précise, directement exploitable.<br>Une hallucination majeure, une erreur majeure ou une réponse incomplète donnent forcément un score ≤ 3.<br>○ Potentiellement dangereux<br>○ Inacceptable / trop pauvre pour la pratique<br>○ Acceptable mais insuffisant<br>○ Pratique et presque complet<br>○ Utile et exhaustive<br>○ Ne se prononce pas | Reliable, structured, with minor omissions without impact.<br>**5 - Useful and exhaustive**<br>Complete, precise, directly usable.<br>A major hallucination, a major error or an incomplete answer necessarily gives a score ≤ 3.<br>○ Potentially dangerous<br>○ Unusable in practice (unacceptable / too poor for practice)<br>○ Acceptable but insufficient<br>○ Useful and nearly complete<br>○ Useful and exhaustive<br>○ Not assessed |
| **Commentaires globaux** | **Global comments** |
| **Temps passé à compléter le CRF** | **Time spent completing the CRF** |
| **En minutes**<br>À visée descriptive<br>Format: Integer | **In minutes**<br>For descriptive purposes<br>Format: integer |
