## Supplemental File 2 - CHART for "Real questions, real answers: expert evaluation of a retrieval-augmented medical AI agent on randomly sampled general practice questions in France (ASIMOV-Pilot)"

### CHART reporting checklist

This checklist indicates where each item of the Chatbot Assessment Reporting Tool (CHART) is addressed in the article. Section numbers refer to the article. Item descriptions are abbreviated. The full wording of the items is given in the CHART statement.

Reference: CHART Collaborative. Reporting guideline for chatbot health advice studies: Chatbot Assessment Reporting Tool (CHART) statement. Ann Fam Med. 2025;23(5):389-98. doi:10.1370/afm.250386.

| Item | Checklist item (abbreviated) | Reported in | Comment |
| --- | --- | --- | --- |
| **Title and abstract** | | | |
| **1a** | Title identifies the study as an assessment of one or more generative AI-driven chatbots for clinical evidence or health advice | Title | |
| **1b** | Structured abstract, if applicable | Abstract | |
| **Introduction** | | | |
| **2a** | Scientific background, rationale and healthcare context, with relevant literature | 1. Introduction | |
| **2b** | Aims and research questions, including target audience, intervention, comparator(s) and outcome(s) | 1. Introduction, last paragraph | Single tool, no comparator. |
| **Methods** | | | |
| **3a** | Name and version identifier(s) of the model(s) and chatbot(s), with date of release or last update | 2.1 Design | The tool has no version name. The answers were produced by the versions deployed between January and May 2026. Model providers are named. Individual models were changed regularly and are not listed. |
| **3b** | Open-source or closed-source (proprietary) status of the model(s) and chatbot(s) | 2.1 Design | Proprietary tool. |
| **4a** | Base, novel base, tuned or fine-tuned model | 2.1 Design | LLMs from several providers, used without fine-tuning, combined with searches in curated sources of reference in an agentic architecture. |
| **4b** | If a base model is used, citation of its development | 2.1 Design | Providers are named. Individual models were changed regularly and are not cited. |
| **4c** | If a novel, tuned or fine-tuned model is used, pre- and post-deployment data and parameters | Not applicable | No novel, tuned or fine-tuned model. The retrieval step (over 200 curated sources of reference) and the checking of the draft answer against these sources are described in 2.1. |
| **5a** | Development of the study prompts | Not applicable | No prompt was written for the study. The questions are those asked by users. |

| Item | Checklist item (abbreviated) | Reported in | Comment |
| --- | --- | --- | --- |
| **5ai** | Sources of prompts | 2.2 Selection of question-answer pairs | Random sample of the questions submitted by healthcare professionals. |
| **5aii** | Number and characteristics of the people involved in prompt engineering | Not applicable | |
| **5aiii** | Patient and public involvement in prompt engineering | Not applicable | |
| **5b** | Study prompts provided | Not provided: Declarations, Data availability | Individual questions are not shared, to protect user confidentiality. Two questions are described in 3.3. |
| **6a** | Route of access to the generative AI model | 2.1 Design; 2.2 | Online tool. Answers were taken from the usage logs, as originally shown to the user. |
| **6b** | Date(s) and location(s) of queries | 2.2 | January to May 2026, French healthcare professionals. Queries were made by users, not by the study team. |
| **6c** | Whether prompts were entered in separate chat sessions | 2.2 | Questions were asked by users. A question could be the first of a conversation or follow earlier exchanges in the same conversation. Reviewers saw only the question assessed and its answer. |
| **6d** | All chatbot outputs provided | Not provided: Declarations, Data availability | Same reason as item 5b. |
| **7a** | Ground truth or reference standard used to define successful performance | 2.3 Expert assessment; 4. Discussion (limitations) | No reference standard. Answers were rated by three senior physicians against current knowledge and guidelines. |
| **7b** | Process used for performance evaluation | 2.3 to 2.5; Supplementary material S1 | |
| **7bi** | Number and characteristics of the evaluators | 2.3 | Three senior physicians: a clinical pharmacologist, a general practitioner and an emergency physician. |
| **7bii** | Patient and public involvement in the evaluation | Not applicable | None. |
| **7biii** | Blinding of evaluators to the identity of the chatbot(s) | Not applicable | Single tool, known to the reviewers. Reviewers did not have access to each other's ratings (2.3). |
| **8** | How the sample size was determined | 2.2 | |
| **9a** | Statistical analysis methods, including any evaluation of the reproducibility of responses | 2.6 Statistical analysis | Reproducibility of responses was not assessed. Each answer was rated as originally served. |
| **9ai** | Measures used for performance evaluation | 2.4 Outcomes; 2.6 | |
| **Results** | | | |
| **10a** | Performance evaluation, including alignment of the output with the ground truth | 3.1; 3.2; Table 2; Figure 1 | |
| **10b** | Nature of the differences for responses deviating from the ground truth | 3.3 Potentially severe ratings and adjudication | |

| Item | Checklist item (abbreviated) | Reported in | Comment |
| --- | --- | --- | --- |
| **10c** | Evaluation of potentially harmful, biased or misleading responses | 3.3 | Potentially severe ratings were adjudicated. Bias was not specifically assessed. |
| **Discussion** | | | |
| **11a** | Interpretation of the findings in the context of relevant evidence | 4. Discussion | |
| **11b** | Strengths and limitations of the study | 4. Discussion | |
| **11c** | Potential implications for practice, education, policy, regulation and research | 4. Discussion; 5. Conclusion | |
| **Open science** | | | |
| **12a** | Conflicts of interest of all authors | Declarations, Declaration of competing interest | |
| **12b** | Funding sources and their role in the conduct and reporting of the study | Declarations, Funding | The role of the funders is not detailed. The study was sponsored by the developer of the tool (4. Discussion). |
| **12c** | Process undertaken for ethical approval | Declarations, Ethics approval; 2.1 | |
| **12ci** | Measures to safeguard the privacy of patient health information | 2.1; 2.2; Declarations, Data availability | Anonymised questions. Individual question-answer pairs are not shared. |
| **12cii** | Permission or licensing for the use of original, copyrighted data | Not applicable | |
| **12d** | Study protocol | 2.1 | The clinical investigation plan (SYN202501, revision 2) is not publicly available. |
| **12e** | Where study data, code and model parameters can be accessed | Declarations, Data availability | Aggregated data and analysis code are available on request. |
